# Altered function of MG23 plays a role in hypertension: evidence from experimental models and rare variants in the UK Biobank

**DOI:** 10.64898/2026.12.18.26370863

**Authors:** Xueyu Guo, Abbi Crichton, Richard C. Edel, Marie Pierce, William Fuller, Colin E. Murdoch, Silvia Paracchini, Samantha J. Pitt

## Abstract

In vascular smooth muscle cells (VSMCs), Ca²⁺ signalling regulates vascular contractility and is disrupted in hypertension through increased Ca²⁺ influx, enhanced sarcoplasmic reticulum (SR) Ca²⁺ release and reduced SR Ca²⁺ reuptake. Mitsugumin 23 (MG23), encoded by *TMEM109*, was recently identified as an SR Ca²⁺ leak channel in cardiac and skeletal muscle cells, and its knockout (KO) was shown to protect against angiotensin II (Ang II) induced cardiac hypertrophy and fibrosis. The role of MG23 in vascular function is understudied. While common *TMEM109* variants have been associated with blood pressure in genetic studies, the potential contribution of rare *TMEM109* variants to cardiovascular disease susceptibility and pathogenesis has not been systematically assessed.

Combining experimental data in biological models with genetic analysis of the UK Biobank (UKBB), we investigated the role of MG23 in blood pressure regulation. MG23-KO mice were protected against Ang II-induced hypertension, and Ca²⁺ responses in isolated VSMCs were regulated by MG23. Rare variant analyses in the UKBB showed an association between *TMEM109 and* hypertension at the gene level pinpointing two specific variants: A210V, which was associated with protection and R229C, which was associated with increased risk. The A210V association was independently replicated in the All of Us cohort. We demonstrated that R229C introduces a palmitoylation site into MG23, providing a plausible mechanistic link between the variant and its association with hypertension. Together, these findings suggest that altered MG23-dependent Ca²⁺ signalling may contribute to vascular reactivity and blood pressure regulation.

## 2. Introduction

Hypertension is the leading preventable cause of premature death worldwide (Mills et al. 2016) (Mills, Stefanescu, and He 2020). It is a complex condition that contributes to the development of numerous cardiovascular diseases, including heart failure, vascular dementia, and stroke (Fuchs and Whelton 2020). Like other complex diseases, hypertension is influenced by a combination of environmental and genetic factors. Genome-wide association studies (GWAS) and rare variant association studies from large whole-exome sequencing (WES) have identified thousands of loci and many genes related with hypertension, explaining around 20% of disease heritability (Keaton et al. 2024) (Surendran et al. 2020) (Stölting et al. 2026). Clinically hypertension is defined as systolic/diastolic blood pressure equal to or greater than 140/90 mmHg, and is directly regulated by cardiac output, peripheral vascular resistance, and arterial elasticity (Harrison, Coffman, and Wilcox 2021). About 20% of patients with hypertension are drug resistant characterised by persistent high blood pressure despite concurrent use of at least three antihypertensive agents of different classes, including a diuretic (Carey et al. 2018). To effectively manage hypertension, an understanding of the mechanisms that drive the phenotype is essential.

In vessels, vascular smooth muscle cells (VSMCs) serve a contractile function to directly modulate vasoconstriction and vasodilation. The primary mechanism regulating the contractile state of VSMCs is a change in intracellular Ca²⁺ concentration ([Ca²⁺]_i_) (Touyz et al. 2018). Ca²⁺ handling in VSMCs is regulated primarily by ion channels, ATPases, exchangers and Ca²⁺ binding proteins (Touyz et al. 2018). In hypertension disruption of Ca²⁺ homeostasis and impaired Ca²⁺ handling in the vasculature promotes sustained vasoconstriction, increased vascular stiffness, and pathological cardiac remodelling (Moosmang et al. 2003) (Sakurada et al. 2003) (Blascke de Mello et al. 2024). Although leakage of Ca²⁺ from the sarcoplasmic reticulum (SR) by the ryanodine receptor (RyR) and the inositol 1,4,5-triphosphate receptor (IP_3_R) represents the major Ca²⁺ leak pathway (Dridi et al. 2020) (Abou-Saleh et al. 2013), increasing evidence suggests the existence of additional Ca²⁺ leak mechanisms that contribute to intracellular Ca²⁺ homeostasis under physiological and pathological conditions (Lemos, Bultynck, and Parys 2021).

Recent work has demonstrated that the ER/SR resident transmembrane protein named Mitsugumin 23 (MG23) functions as a mediator of Ca²⁺ leak (Watanabe et al. 2024) (Watanabe et al. 2025) (Dorward et al. 2026). Encoded by the gene *TMEM109*, MG23 is broadly expressed across multiple cell types with high expression in cardiac, skeletal, and vascular smooth muscle (GTEx Portal). Leakage of Ca²⁺ from the SR is a key driver of cardiac dysfunction, accordingly our recent work showed that knock out (KO) of MG23 protects against pressure-overload induced left ventricular cardiac hypertrophy (Dorward et al. 2026). In addition to its role in Ca²⁺ handling, MG23 has been implicated in ER stress-induced apoptosis following etoposide treatment and UVC irradiation (Yamazaki et al. 2010) (Yamashita et al. 2013). The abundant expression of MG23 in vascular smooth muscle suggests a previously unexplored role in controlling vascular Ca²⁺ signalling, contractility, and ultimately blood pressure regulation.

S-palmitoylation is a reversible lipid modification that regulates the trafficking, localisation, stability, and activity of many membrane-associated proteins (Main and Fuller 2022) (Jindal et al. 2008) (Kuo et al. 2023) (Fredericks et al. 2014) (Chaube et al. 2014) (Gök et al. 2021). The reversible conjugation of the 16-carbon fatty acid, palmitate, to intracellular cysteine (Cys) residues through thioester bonds was catalysed by zinc-finger DHHC palmitoyl acyltransferases (PATs) (Mitchell et al. 2006). In the cardiovascular system, several key Ca²⁺-handling proteins, including ion channels, transporters, and signalling molecules, are subject to palmitoylation, with changes in palmitoylation status influencing intracellular Ca²⁺ homeostasis, vascular reactivity, and cardiac function (Zhang et al. 2025) (Gilchrist, Dickson-Murray, and Fuller 2026). A recent affinity enrichment proteomics study in human T cells, identified MG23 as the most enriched interacting partner of the palmitoyl acyltransferase (Haxhiraj et al. 2024). However, human MG23 is devoid of any cysteine residues and consequently lacks the capacity for palmitoylation.

Human genetic studies have identified many hypertension-associated genes, yet *TMEM109* has not emerged as a prominent candidate. However, suggestive associations have been identified in large scale studies. For example, Lee and colleagues reported an association between rare *TMEM109* variants and heart failure (*P* = 0.005) (Lee et al. 2025). A separate UK Biobank (UKBB) association study incorporating predicted functional impact scores for common coding variants (minor allele frequency > 1%) identified a significant association between *TMEM109* and diastolic blood pressure (FDR Q-value = 0.0042, R = 0.0086) (Brandes, Linial, and Linial 2020). Therefore, although not a top-ranking risk factor, genetic studies implicate *TMEM109* in blood pressure regulation. While Brandes’s analysis was conducted by aggregating variants effect at gene level, the role of specific rare *TMEM109* variants has not been systematically investigated.

Here we conducted a targeted investigation of the role of MG23 in blood pressure regulation. We first examined whether MG23 regulates Ca²⁺ homeostasis in vascular smooth muscle by assessing Ca²⁺ responses in VSMCs isolated from WT and MG23-KO mice. Next, we evaluated the physiological role of MG23 by measuring blood pressure in WT and MG23-KO mice subjected to Ang II treatment. Finally, we investigated the contribution of rare variants in *TMEM109* to human diseases by performing a phenome-wide association study (PheWAS) in the UKBB. Following confirmation of a gene-level association with hypertension, we performed single-variant association analyses and functionally characterized the top hypertension-associated variants to understand the molecular mechanisms linking *TMEM109* to blood pressure regulation.

## 3. Methods

### 3.1 Ethics statement

The UKBB resource was approved by the UK Biobank Research Ethics Committee and all participants provided written informed consent to participate. Use of UKBB data was performed under application number 116339.

The institutional ethical committees of the University of St Andrews, University of Dundee, granted a favourable ethical opinion (BL17096) for the use of experimental animals in this study. The care and sacrifice of animals used conformed to the United Kingdom Animals Scientific Procedures Act 1986 and were approved by the local Welfare and Ethics Committee. Animal work was carried out under project licenses P82006EDF (SJP) and P92B6930F (CM).

### 3.2 Mouse models

*Mg23* knockout (*Mg23*-KO) mice were generated as previously described (Watanabe et al. 2024) and maintained on a C57BL/6J genetic background. Male *Mg23*-KO mice and age-matched wild-type (WT) controls were studied at 12 weeks of age. Mice were housed under standard conditions with free access to food and water and maintained on a 12 h light/dark cycle.

Angiotensin II (Ang II) induced hypertension model was conducted by implanting osmotic pump (Model 1002; Alzet, Cupertino, CA, USA) subcutaneously under anaesthesia (isoflurane) and loaded with either saline (vehicle) or Ang II. Pumps delivered Ang II at a rate of 1.1 mg/kg/day for 10 days, as described previously (Murdoch et al. 2014). Aortic blood pressure was measured using a 1.2F catheter connected to ADVantage system (Transonic, ON, Canada) inserted into the aorta via the right carotid artery under isoflurane (1.5% – 2%) anaesthesia while maintaining the heart rate > 450bpm and temperature 37°C using a homeopathic heating mat.

### 3.3 Vascular Smooth Muscle cell (VSMC) isolation

Mesenteric blood vessels were carefully dissected from the mouses abdominal cavity and rinsed in physiological salt solution (PSS). Under a stereo microscope, residual fat was gently teased away from the mesenteric arteries before VSMC cell isolation.

Vessels were digested at 37°C first in a solution of 0.1 mM Ca²⁺ containing 0.9 mg/ml Bovine Serum Albumin (BSA), 1.1 mg/ml papain and 0.9mg/ml dithioerythritol for 31 mins, then further digested for 12.5 mins in 0.1 mM Ca²⁺ solution containing 0.9 mg/ml BSA, 0.6 mg/ml collagenase and 0.8 mg/ml hyaluronidase. 2 mL 0.1mM Ca²⁺ solution containing 0.9 mg/ml BSA was added to the residual solution and triturated gently to release individual VSMC. The solution was transferred to an 8-well-plate (Ibidi, cat no. IB-80806, Planegg, Germany) and maintained on ice for 1 hr.

### 3.4 Cell Loading with Fluo-4 AM

Cells were loaded with 2 µM Fluo-4 (Invitrogen, F14201, UK) in calcium free PSS solution for 20 mins at room temperature, 12 oscillations/minute (Stuart See-Saw Rocker). Cells were de-esterified for 5 mins in fresh calcium free PSS solution before imaging.

### 3.5 Live Cell Imaging

Cells were imaged using an Epifluorescent Leica DMi8 microscope and LAS X Software (Version 2.10.17) (Leica Biosystems, Wetzlar, Germany). Cells were viewed using a 20x objective and images captured on a Hamamatsu 4 ORCA-flash 4.0 v3 digital camera (Hamamatsu Photonics, Shizuoka, Japan) at a frequency of 2 Hz, exposure 481 ms -excitation at 488nM and emission collected using a >500-550 nm band pass filter. A time lapse interval was set to collect images every 0.5 of a second, for 5 mins, for a total of 602 images. A control period of 40 seconds was first obtained to assess viability and baseline fluorescence of VSMCs. At 40 seconds, cells were dosed with 10 mM caffeine for SR Ca²⁺ assessment.

### 3.6 Image Analysis

5-minute recordings were exported as TIF files, and imported and analysed in ImageJ (FIJI, USA) as a stack converted to 8-bit. The mean grey density of individual cells was measured, and data output transferred to Microsoft Excel (Microsoft, USA) to measure relative fluorescence variation (ΔF/F0). F0 = baseline fluorescence intensity, while ΔF = fluorescence intensity at *x* timepoint. A maximal (ΔF/F0) value, in response to caffeine, was read from the graph to assess SR Ca²⁺ store levels.

### 3.7 Study population and definitions of phenotypes

The UK Biobank (UKBB) is a large population-based prospective cohort study from the United Kingdom with deep phenotypic and genetic data on approximately 500,000 individuals aged 40-69 at enrolment (Sudlow et al. 2015). Phenotypes used in phenome wide association study (PheWAS) were described at (Karczewski et al. 2022), and in total we used 845 disease phenotypes and medical conditions across 18 categories. Curated CVD phenotypes were defined according to previous studies (Jurgens et al. 2022) (Wu et al. 2019), where disease cases were defined using records from medical history interviews, in- and outpatient ICD-9 and -10 codes, operation codes, and death registry records (Supplementary table 2). The breakdown of prevalent and incident cases for CVD traits, as well as baseline characteristics are presented in Supplementary table 1. Controls for the curated CVD phenotypes only include individuals without any of the CVD definition codes. codes.

### 3.8 Quality control and variant annotation

For sample-level quality control, we only included white ethnicity individuals with available WES data and the following covariates data: the top 20 genetic principal components, sex, age. See Supplementary Table 3 for the corresponding UKBB data fields used for sample-level quality control. We processed exome sequencing data from 469,835 UKBB participants following a previously published cloud-based pipeline (Karczewski et al. 2022). A high-quality dataset of 469,259 individuals passed sample-level quality control, of whom 442,382 individuals of European ancestry, including related individuals, were retained for analysis.

As for variant-level quality control, we first split multiallelic sites of *TMEM109* to represent separate bi-allelic sites. All calls that did not pass the following hard filters were then set to no-call (./.) in downstream analysis: Quality (QUAL) < 30 & Alternative Quality (AQ) < 30 & Read Depth (DP) < 10 & Genotype Quality (GQ) < 20.

The predicted impact of variants on proteins and transcripts was annotated using the Variant Effect Predictor (VEP) (McLaren et al. 2016). The Loss-of-Function Transcript Effect Estimator (LOFTEE) plug-in implemented in VEP was used to identify high-confidence predicted loss-of-function variants (pLOF), which include frameshift indels, stop-gain variants and splice site disrupting variants (Karczewski et al. 2022). Allele frequency of each variant in *TMEM109* was extracted by DNAnexus cohort browser (https://documentation.dnanexus.com/user/cohort-browser). Nonsynonymous rare variants were defined as missense and pLoF variants with the minor allele frequency (MAF) < 0.05 within the UKBB.

### 3.9 Rare variant association analysis

We used REGENIE v4.1.2 to perform single-variant and gene-based association test adjusting for age, sex, age2 and the first 20 ancestral principal components, as well as interaction terms of age * sex and age2 * sex (Mbatchou et al. 2021). REGENIE was performed in two main steps, and we used a similar fashion to the approach used in Kim et al., 2026. Briefly, in step1, variants from the exome sequence data with MAF > 1%, minor allele count (MAC) >100, missing call rate < 10% and Hardy–Weinberg equilibrium *P* value < 1 × 10^−15^ and samples with missing rate < 10% were used to fit a whole genome regression model that captures a good fraction of the phenotype variance attributable to genetic effects. We also pruned the variants with PLINK (Purcell et al. 2007) using window sizes of 500 variants, shifted by 50 variants, and LD r^2^ > 0.2. In step 2, we ran a single-variant test for *TMEM109* rare damaging variants and gene-based tests (burden, SKAT and SKAT-O) for three variant consequence groups/masks (Group A, pLoF; Group B, Missense; Group C, all pLoF and missense). We applied a Firth correction for associations with *P* values < 0.05.

To evaluate the systematic biases in the association results, we calculated the genome inflation factor (λ-GC). We used *P*-values from the gene-level association results. First, convert *P*-values to Chi-Squared Statistics (χ^2^), after calculating the median of χ^2^ then compare it with the theoretical median (0.456). The inflation factors were calculated separately for the 3 variant groups used in the gene-based test.

### 3.10 Follow-up association tests

Dosage effect of A210V allele on diastolic blood pressure

Automated diastolic blood pressure measurements (Field ID 4079) were used for analysis. The dosage effect of the A210V allele was evaluated using PLINK’s linear regression model (--linear), with adjustment for age and sex. *P* value corresponding to the additive (ADD) term was used for inference. Then analysis was performed on female and male individuals separately to evaluate the sex difference.

Meta-analysis of UKBB and All of Us for the association of A210V and hypertension

Summary statistics for the association of A210V and hypertension were from the All of Us result browser (Lu et al. 2026) (all by all, https://allbyall.researchallofus.org/), restricted to participants of European genetic ancestry. Effect estimates were aligned to the same effect allele prior to meta-analysis. The two cohorts were meta-analysed by fixed-effect inverse-variance weighted meta-analysis, from which the P-value and Beta value were reported. Analyses were performed in Python 3 using NumPy and SciPy, and two-sided *P* < 0.05 was considered statistically significant.

### 3.11 The prediction of palmitoylation modification sites

For palmitoylation sites prediction of the R229C-MG23, 5 tools were implemented using default parameters: MusiteDeep, Sitetack, MIND-S, MTPrompt-PTM, GPS-Paml 5.0 (Wang et al. 2020) (Gutierrez et al. 2024) (Yan et al. 2023) (Han et al. 2025) (Ning et al. 2021).

### 3.12 Plasmid construction and mutagenesis

MG23 R229C variant was generated from a pcDNA3.1 vector expressing human MG23 (Supplementary Figure 10) by site directed mutagenesis using the Q5 mutagenesis kit (New England Biolabs, USA) following the manufacturer’s instructions with the primers R229C-MG23 Fwd: GCT GCG CTG GTG CCA GAG GCG AG and R229C-MG23 Rev: TCC TCC ACC TG CGT TCC AGC using a Tm of 71°C. The mutagenesis was then confirmed by sanger sequencing using the following primers MG23 Fwd: TGC CTT GGG ACT AGC TGG TGA T; MG23 Rev: CCT GCT CCC CAC AGC AGG AAG GT (Supplementary Figure 10).

### 3.13 Palmitoylation assays and western blotting

Protein S-palmitoylation was assessed using a modified acyl biotin exchange (ABE) assay. HEK293 cells expressing WT-MG23 or R229C-MG23 were lysed in 100 mM HEPES, 1 mM EDTA, 2.5% SDS and 1% methyl methanethiosulfonate (MMTS), pH 7.5. Lysates were incubated at 40°C for 4 h to block free cysteine residues. Proteins were acetone precipitated, collected by centrifugation, washed five times with 70% acetone, air-dried and resuspended in binding buffer (100 mM HEPES, 1 mM EDTA, 1% SDS, pH 7.5). An aliquot was retained as an unfractionated input sample.

For ABE analysis, biotin-HPDP (final concentration 0.35 mM) and freshly prepared hydroxylamine (HA; final concentration 250 mM, pH 7.5) were added to the remaining lysate, and samples were incubated for 1 h at room temperature with end-over-end mixing in the dark. Hydroxylamine-mediated cleavage of thioester bonds exposed cysteine residues previously modified by palmitoylation, allowing their biotinylation by biotin-HPDP. Proteins were subsequently precipitated by methanol/chloroform extraction, washed with methanol, air-dried and resuspended in binding buffer.

Samples were diluted four-fold in dilution buffer (100 mM HEPES, 1 mM EDTA, 1.25% Triton X-100, pH 7.5) and incubated with streptavidin agarose beads for capture of biotinylated proteins. Following five washes in streptavidin wash buffer (100 mM HEPES, 1 mM EDTA, 0.2% SDS, 1% Triton X-100, pH 7.5), bound proteins were eluted in reducing SDS sample buffer and analysed by SDS-PAGE and immunoblotting.

Both unfractionated sample and biotinylated sample were then size-fractionated by SDS-PAGE. Blots were probed with anti-MG23 antibodies from Rabbit (1:7500, HPA011785, Sigma) and secondary goat anti-rabbit-HRP-Ab (1:10000, ab97051, Abcam). Antibodies against flotillin 2 are from BD Biosciences. Images were acquired using a LiCOR Odyssey FC and analysed using Image Studio (LI-COR).

### 3.14 Alphafold3 structural modelling of the C-terminal domain of WT and mutant MG23

The C-terminal domain of human MG23 (UniProt Q9BVC6; 39 amino acids) was modelled using AlphaFold3 (Abramson et al. 2024) (Pijning 2026) (https://alphafoldserver.com/). Predictions included homodimers of WT MG23, A210V MG23, R229C MG23 and R229C-palm MG23, heterodimers of WT-A210V MG23, WT-R229C MG23, WT-R229C-palm MG23 and R229C-R229C-palm MG23, as well as homo-hexamers of R229C MG23 and R229C-palm MG23. Each oligomeric state was modelled in 5 independent runs using distinct random seeds (10, 20, 30, 40, 50) to capture conformational variability and assess structural robustness. Confidence metrics including pLDDT (per atom confidence) and predicted TM-score (pTM, whole structure) and interface predicted TM-score (ipTM, relative position of subunits with a complex) were used for quality control.

### 3.15 Statistical analysis

Statistical analysis was performed using GraphPad Prism software (GraphPad; CA, USA). For animal work, data was tested using a Spearman’s test for heteroscedasticity before an appropriate statistical test was confirmed. Analysis specified in figure legends. Unless otherwise stated, data is shown as individual data points with a bar for mean. Animal blood pressure measurements were assessed for significance using a Two-way ANOVA with post hoc Tukey’s test. VSMC SR Ca²⁺ store-level measurements were tested for significance using T-test.

## 4. Results

### 4.1 MG23-KO mice are protected against Ang-II-induced hypertension

MG23 plays a role in the leakage of Ca²⁺ from SR stores in both cardiac and skeletal muscle (Watanabe et al. 2024) (Dorward et al. 2026). To characterise the role of MG23 in VSMC intracellular Ca²⁺ dynamics, we assessed SR Ca²⁺ store levels by the application of caffeine (10 mM). SR Ca²⁺ store level, represented by peak ΔF/F0 response, was significantly lower in VSMCs isolated from MG23-KO animals compared to WT animals (WT mean 2.391 and MG23-KO mean 1.809; *P* < 0.0001) (Figure 1C). This reduction is likely a result of increased Ca²⁺ spark frequency, due to store overload, as previously observed in isolated cardiomyocytes prepared from MG23-KO mice (Dorward et al. 2026).

**Figure 1.**
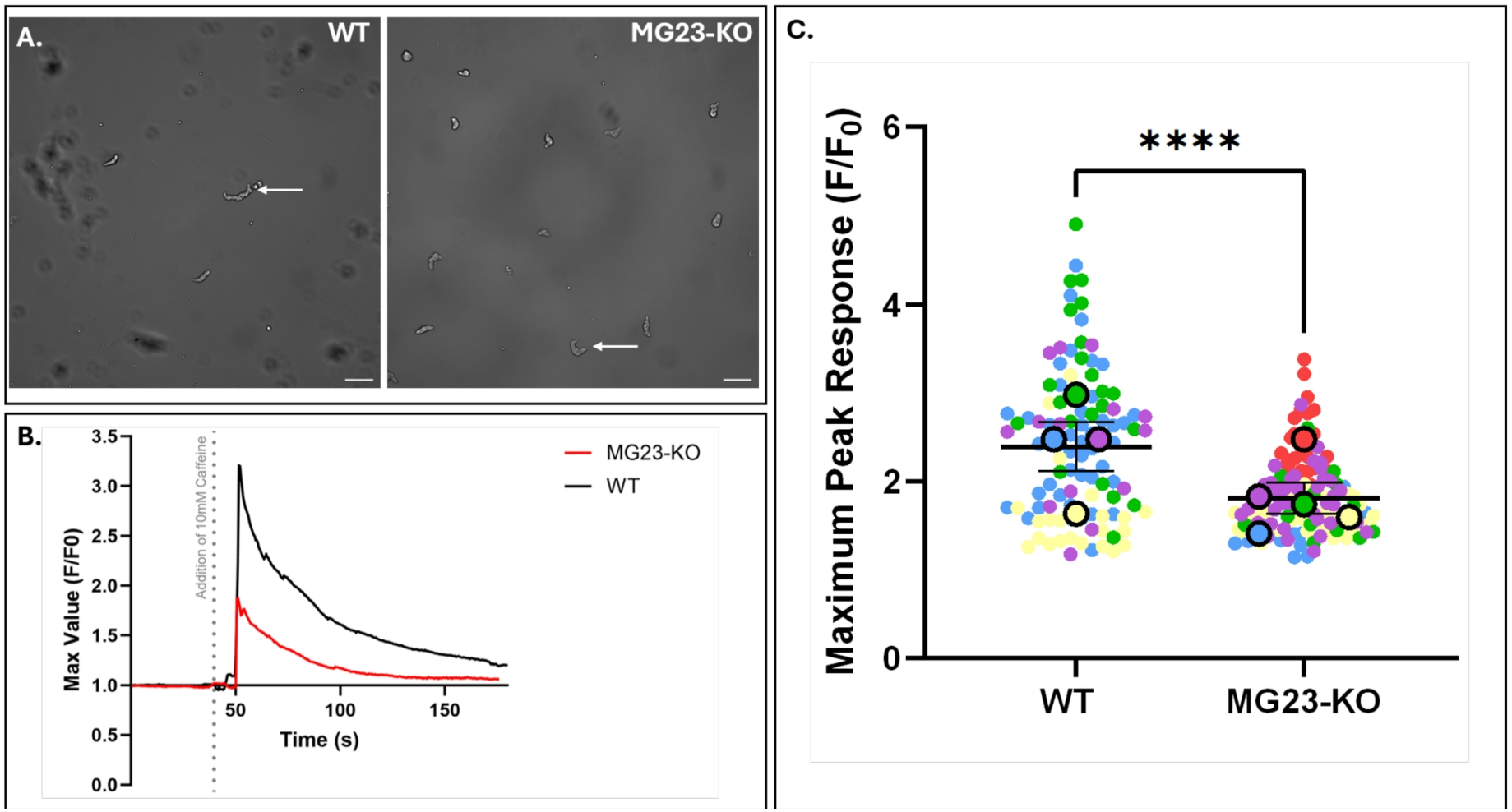
SR Ca²⁺ content is altered in Mg23-KO VSMCs. **(A)** Representative images of VSMCs isolated from MG23-WT mice and MG23-KO mice. Cells of selected morphology indicated by arrows, scale bar is 50µM. **(B)** Example trace of caffeine response in a WT and MG23-KO VSMC. Cells were treated with 10mM caffeine after 40s indicated by grey dashed line. (**C)** Comparison of SR Ca²⁺ store level, maximum peak response (ΔF/F0), in response to stimulus with 10mM caffeine in WT and MG23-KO VSMCs. MG23-WT n = 106 cells, 4 biological replicates (colours). MG23-KO n = 133 cells, 5 biological replicates (colours). Statistical analysis was performed using T-test. *P* < 0.05 was considered statistically significant. **** represents a significance of *P* < 0.0001.

SR Ca^2+^ leak is a key driver to vascular dysfunction in hypertension (Touyz et al. 2018). To investigate the role of MG23 in the progression of hypertension, Ang II (1.1 mg/kg/day) osmotic pumps were implanted in WT and Mg23-KO mice to induce Angiotensin II induced hypertension (Murdoch et al. 2011). To evaluate cardiovascular responses to Ang II treatment, we measured systolic, diastolic and mean arterial blood pressure, alongside heart rate, in anaesthetised WT and MG23-KO mice using invasive aortic catheterisation. In WT mice, Ang II infusion significantly increased systolic, diastolic and mean blood pressure (Figure 2 A-C) with no effect on heart rate. In MG23-KO mice, there were no significant changes in blood pressure following Ang II treatment. Interestingly, in the Ang II treatment group, a significant reduction of diastolic blood pressure was found in MG23-KO mice compared to WT controls (Figure 2B). There were no significant differences in heart rates between the groups (Figure 2D).

**Figure 2.**
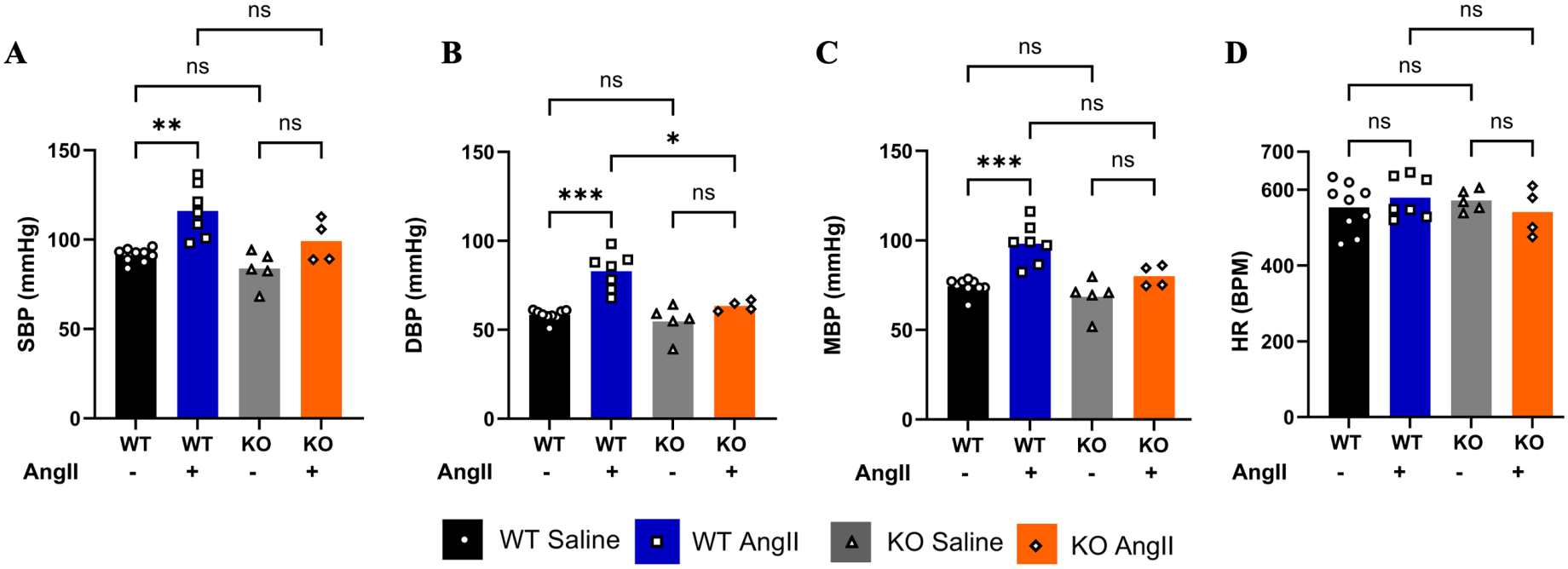
MG23-KO mice protect against Ang II induced high blood pressure. Male wildtype (WT) and MG23-knockout (KO) mice were implanted with osmotic minipumps delivering either saline (−) or angiotensin II (Ang II; +, 1.1 mg/kg/day) for 10 days. Systolic (**A**), diastolic (**B**), and mean (**C**) aortic blood pressure were measured under isoflurane anaesthesia (1.5 – 1.8%) using an intra-arterial catheter advanced into the aorta via the right carotid artery. Heart rate (**D**) was also assessed and was comparable across experimental groups. Statistical analysis was performed using two-way ANOVA followed by Tukey’s post hoc multiple-comparisons test. *P* < 0.05 was considered statistically significant. ns: non-significant; * *P* < 0.05, ** *P* < 0.01 and *** *P* < 0.001.

### 4.2 PheWAS of *TMEM109* rare variants implicates MG23 in blood pressure regulation

To explore the potential role of MG23 in human cardiovascular diseases, we performed a phenome-wide association study (PheWAS) of *TMEM109* rare variants in the UKBB. After sample-level quality control, 442,382 European individuals were retained for analysis (Supplementary Table 1). A total of 518 *TMEM109* variants were identified in the UKBB exome sequencing data, of which 515 passed variant-level quality control. Rare variants including 150 missense and 25 pLoF variants were retained for gene-based burden tests. We analyzed 845 phenotypes, including 80 quantitative traits and 765 disease endpoints defined by self-reported medical conditions and International Classification of Diseases (ICD-9/ICD-10) codes. The PheWAS results demonstrated calibrated *P*-values across variant groups, with genomic inflation factors (λ) ranging from 0.99 to 1.02, except for the pLoF variants (λ = 0.3), likely reflecting their limited number (Supplementary Figure 1).

Using a Bonferroni-corrected significance threshold of *P* < 5.92×10⁻⁵ (for 845 phenotypes), *TMEM109* missense variants were significantly associated with lower risk of hypertension (self-reported; *P* = 3.63×10⁻⁵, β = -0.04) and were strongly linked to decreased level of diastolic blood pressure (DBP) (*P* = 2.14×10⁻⁴, β = -0.2) (Figure 3A) (Supplementary Table 4). A nominal association with reduced systolic blood pressure (SBP) was also observed (*P* = 0.0097, β = -0.25). The robust association between *TMEM109* missense variants and the reduced risk of hypertension as well as the reduced level of diastolic blood pressure suggests that altered function of MG23 may attenuate hypertension progression by altering vascular tone.

**Figure 3.**
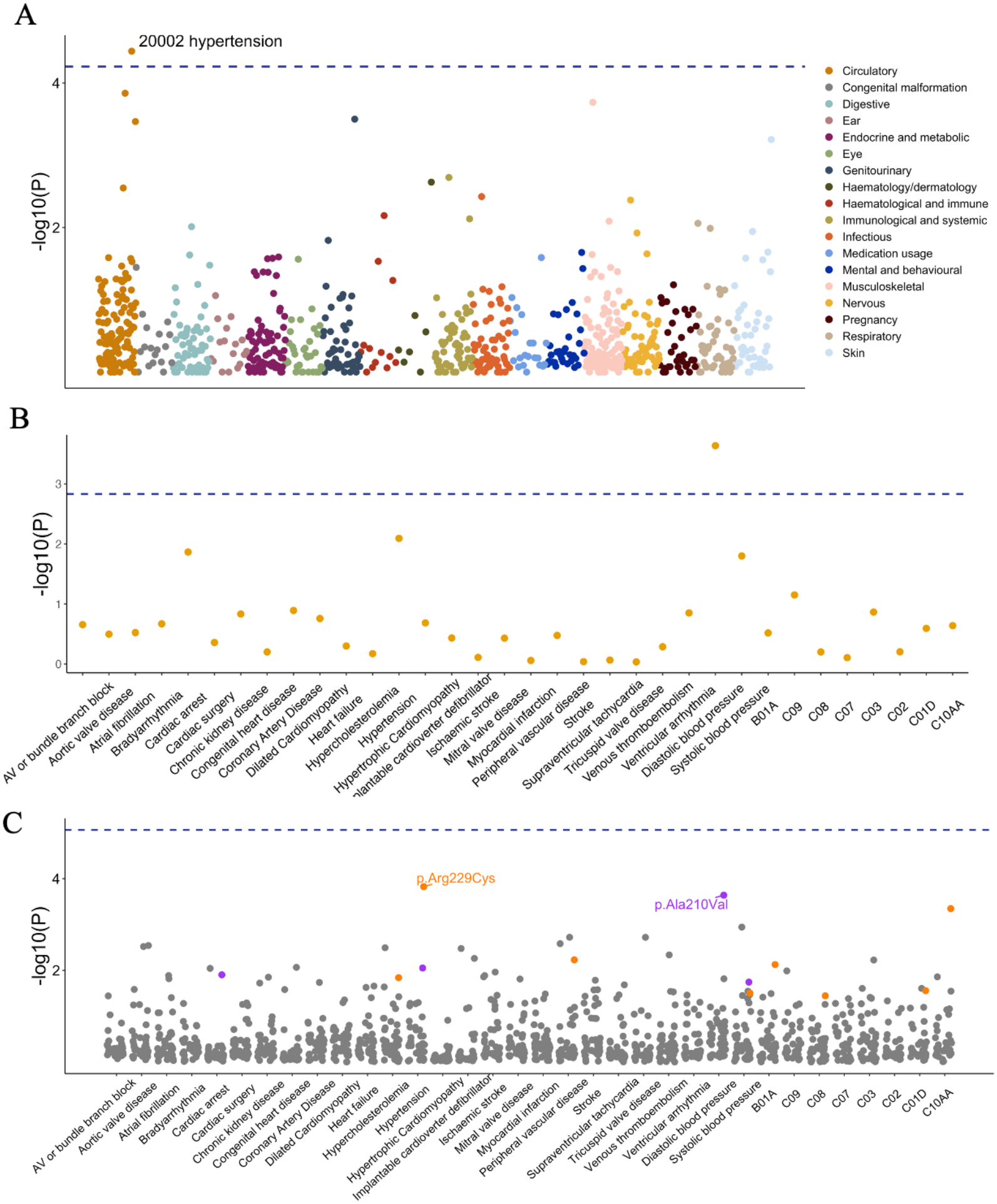
Rare variant association analysis of *TMEM109.* Gene-level burden tests of rare *TMEM109* missense variants across **(A)** 845 UKBB phenotypes and **(B)** 34 curated CVD traits. Phenotypes in **A** are grouped into 18 categories according to the UKBB phenotype catalogue. Results shown are from the missense burden test; corresponding analyses of pLoF and combined missense + pLoF variant sets are provided in Supplementary Table 4 and Supplementary Figure 3A, respectively for (A) and (B). Dashed lines indicate the Bonferroni-corrected significance thresholds (*P* = 5.92 × 10⁻⁵ for A; *P* = 1.47 × 10⁻³ for B). **(C)** Single-variant association analysis of rar*e TMEM109* missense variants across the 34 curated CVD traits. The Manhattan plot displays association statistics for all variant–trait pairs involving 150 rare missense variants and 34 CVD traits. The dashed line represents the Bonferroni-corrected significance threshold (*P* = 8.40 × 10⁻⁶), correcting for all 175 tested coding variants (150 missense and 25 pLoF) across 34 traits. Two candidate variants with *P* < 5 × 10⁻⁴ are highlighted: A210V (purple), associated with decreased hypertension risk, and R229C (orange), associated with increased hypertension risk. Additional nominally significant associations (*P* < 0.05) for the two variants are shown in corresponding colours. Complete single-variant association results are provided in Supplementary Table 6.

### 4.3 Gene-level associations of *TMEM109* with cardiovascular outcomes

We then curated 24 cardiovascular disease phenotypes spanning diverse clinical outcomes for gene-based association analysis. Given the mechanistic relevance of medication-use phenotypes (Wu et al. 2019), we included 8 classes of medications for CVD treatment as well. Compared with the broader circulatory traits used in the PheWAS, these curated phenotypes follow more refined definitions (Supplementary Table 2) (Jurgens et al. 2022) (Wu et al. 2019).

Across the 34 curated CVD traits the most pronounced association is between *TMEM109* missense variants and reduced DBP, which is consistent with the PheWAS results (Figure 3B). The burden signal was driven primarily by missense variants as expected from their greater numbers in the exome (Supplementary Figure 2) (Karczewski et al. 2022). Three additional phenotypes reached nominal significance (*P* < 0.05): decreased SBP, reduced hypertension risk and reduced risk of cardiac arrest under the missense-variant burden (Figure 3B) (Supplementary Table 5). Concordant with the observed blood-pressure-lowering effects, carriers of *TMEM109* missense variants showed a trend toward reduced use of antihypertensive medications, including C09 agents targeting the renin–angiotensin system and C03 diuretics, although this trend did not reach statistical significance (Supplementary Table 5).

### 4.4 Variant-level analyses identify A210V and R229C as hypertension-associated variants

To pinpoint specific variants contributing to the hypertension signal, we performed single-variant association analysis on the 175 rare variants across the 34 CVD phenotypes. In the absence of statistically significant associations after multiple testing correction (*P* < 8.40 × 10^⁻6^), we prioritized two variants showing the strongest signals: missense variants p.Arg229Cys (R229C) and p.Ala210Val (A210V) (Figure 3C).

A210V exhibited the strongest association with diastolic blood pressure (*P* = 2.29×10⁻^4^, β = -0.22). Excluding A210V from the missense-variant burden test abolished the DBP-lowering effect (*P* = 0.97, β = 0.0081) (Supplementary Figure 3B). Among all variants tested, A210V is the most frequent (MAF = 0.038), with 522 European homozygous carriers in the UKBB. We then evaluated its allelic effect on diastolic blood pressure level. Using the additive model in PLINK, we observed a significant dosage-dependent reduction in DBP (*P* = 1.30×10⁻⁴, β = – 0.22), with a stronger effect in females (*P* = 1.20×10⁻³, β = –0.26) than in males (*P* = 0.027, β = –0.19) (Supplementary Figure 4). A210V carriers also exhibited a reduced risk of hypertension (*P* = 0.0089, β = -0.03), cardiac arrest, as well as lower SBP (*P* < 0.05). In the phenome-wide analysis across 845 traits, A210V’s protective pattern was largely preserved, except for an increased risk of back pain (*P* < 0.001) (Supplementary Figure 5A).

In contrast, the phenome-wide test of R229C indicated an elevated disease risk among its carriers (*P* < 0.001) (Supplementary Figure 5B). Within the curated CVD phenotypes, R229C was associated with increased odds of hypertension (*P* = 1.49×10^⁻4^, β = 0.52), peripheral vascular disease (*P* = 5.90 ×10⁻³, β = 0.89), use of antithrombotic agents (B01A; *P* = 7.49×10⁻³, β = 0.46), and an even stronger association with statin use (C10AA; *P* = 4.50×10⁻⁴, β = 0.60) (Figure 3C). R229C carries also showed increased risk of hypercholesterolemia and increased usage of C01D vasodilators and C08 calcium channel blockers (*P* < 0.05) (Figure 3C).

We then queried the All of Us results browser to examine the association of the two candidate variants with hypertension in an independent cohort (Lu et al. 2026). A210V was nominally associated with a reduced risk of hypertension (*P* = 0.048, β = −0.04). R229C had a higher allele frequency in cases than in control but the association did not reach statistical significance (*P* = 0.65, β = 0.10). The meta-analysis between UK Biobank and All of Us showed an association between A210V and reduced risk of hypertension with *P* = 0.0011 (β = −0.04) (Supplementary Table 9).

### 4.5 R229C creates a novel palmitoylation site and is predicted to alter MG23 C-terminal structure

Beyond their statistical associations with hypertension, the C-terminal locations of A210V and R229C suggest that they may alter the post-translational modification (PTM) landscape of MG23 (Supplementary Figure 6A). We therefore investigated whether these variants disrupt existing PTMs or introduce new modification sites. Given that MG23 has been identified as an interacting partner of the palmitoyl acyltransferase DHHC20 (Haxhiraj et al. 2024), we examined whether the introduction of a cysteine residue resulting from the R229C variant creates a novel palmitoylation site.

Three of five prediction tools identified Cys229 as a potential palmitoylation site in R229C-MG23 (Figure 4A). Acyl-biotin exchange (ABE) assays then experimentally confirmed palmitoylation of R229C-MG23, whereas no palmitoylation signal was detected in wild-type MG23 (Figure 4B). Together, these computational and experimental findings establish that the R229C substitution introduces a bona fide palmitoylation site into MG23.

**Figure 4.**
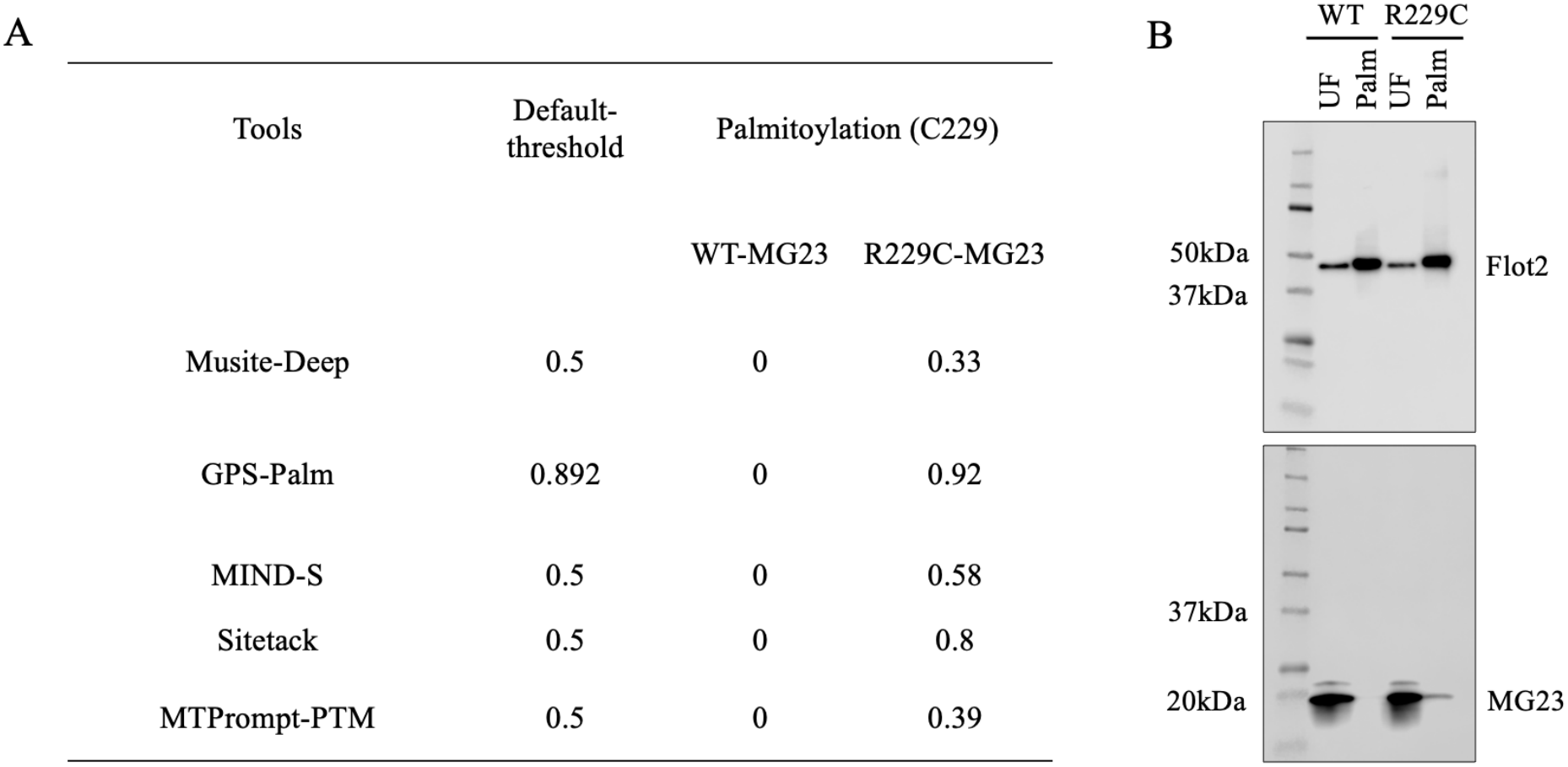
Cys-229 is accessible for palmitoylation modification. **(A)** Predicted probability of palmitoylation at Cys229. GPS-Palm, MIND-S and Sitetack consistently supported palmitoylation of R229C-MG23 using default threshold. Predictions of other cysteine-introduced *TMEM109* variants is present in Supplementary Table 8. **(B)** Palmitoylated proteins (Palm) were purified by acyl biotin exchange and immunoblotted alongside their respective unfractionated cells lysates (UF). The constitutively palmitoylated protein flotillin 2 is shown as a positive control for the assay. Representative of three independent experiments.

The C-terminal domain of MG23 shares high sequence similarity with the C-terminal tail of myosin heavy chain (Nishi et al. 1998), whose dimerization is mediated by its C-terminal rod domain (Trybus et al. 1997). We therefore assessed computationally if the C-terminal located candidate variants, or the palmitoylation itself, affected the clustering of the C-terminal region. AlphaFold3 predicted that C-terminal domains of WT, A210V, R229C and palmitoylated R229C (R229C-palm) MG23 all form similar α-helical coiled coils with high confidence (Supplementary Figure 6B). Of these, the R229C-MG23 showed the largest change with the helices converging towards the C-terminal end and a shorter interchain distance around residue 229 (Supplementary Figure 6C). A further prediction showed that 6 subunits of R229C-MG23 and R229C-palm-MG23 C-terminals formed a more stable bundle shaped structure than the WT and A210V-MG23 (Supplementary Figure 6D).

## 5. Discussion

Through the combined analysis of UKBB data and an experimental animal model, our study shows for the first time a role for MG23 in hypertension. Using an Ang II-induced hypertensive MG23-KO mouse model, we showed that the absence of MG23 has a protective effect. We also showed a role for MG23 in regulating VSMC Ca²⁺ dynamics. Analysis of *TMEM109* in the UKBB revealed genetic associations with hypertension. The top two associated variants are both located in the C-terminus and showed protective (A210V) and risk (R229C) effects on hypertension. Mechanistically, R229C introduced a palmitoylation site to MG23. These findings suggest that MG23 contributes to Ca²⁺ signalling in VSMCs and that altered function of MG23 plays a role in blood pressure regulation.

Using a MG23-KO mouse model, we demonstrated that MG23 knockout protects against Ang II-induced hypertension, and that MG23-KO VSMCs have reduced SR Ca²⁺ store content. Previously, using the same model, we showed that knockout of MG23 protects the heart against Ang II-induced cardiac dysfunction, and in cardiac tissue MG23 behaves as a SR Ca²⁺ leak channel (Dorward et al. 2026). MG23-KO cardiomyocytes likewise had reduced SR Ca²⁺ content, likely attributed to hyperactivity of RyR2 sensitised by the raised luminal Ca²⁺ following loss of MG23 (Dorward et al. 2026). Dysregulated SR Ca²⁺ release is a recognised mechanism of vascular dysfunction in hypertension: smooth muscle-specific deletion of IP₃Rs, for example, reduces agonist-induced contraction and attenuates Ang II-induced hypertension in mice (Zhou et al. 2008) (Lin et al. 2016) (Gabani et al. 2019) (Dridi et al. 2022).

Given our mechanistic findings, we next investigated rare variants of *TMEM109* in human diseases. Individuals carrying two loss-of-function alleles (human KO) offer an opportunity to observe phenotypic consequences of complete protein inactivation. However, the rarity of pLoF variants in *TMEM109* within the UKBB meant that equivalent human KO was unavailable, and consequently the burden of these variants was insufficient to detect any significant phenotypic associations. Unlike pLoF variants, which act in one direction on the protein, missense variants can either enhance or impair protein function and may therefore shift a phenotype in either direction. Our PheWAS analysis highlighted a protective effect on hypertension driven principally by the missense variant A210V. It also showed additive effect to diastolic blood pressure, with greater protection on homozygous carriers (Supplementary Figure 4).

A protective effect from rare missense variants is unusual as evolutionarily they tend to be deleterious to function and phenotype (Kryukov, Pennacchio, and Sunyaev 2007). The relationship between the functional consequences of an amino acid substitution and its effect on human health is not always concordant, and in fact, protective alleles usually confer protection against diseases by disrupting protein function (Kryukov, Pennacchio, and Sunyaev 2007). The clearest precedent is proprotein convertase subtilisin/kexin type 9 (*PCSK9)*, where loss-of-function rare alleles that decrease low-density lipoprotein cholesterol have informed cardiovascular therapy (Cohen et al. 2006). Notably, many of the clinically relevant protective alleles in *PCSK9* are missense variants with a loss-of-function effect on the protein (Figure2 in (Harper, Nayee, and Topol 2015). The functional consequence of the A210V variant and whether it confers a gain or loss of MG23 function remains undetermined. Our mouse data suggested that the complete loss of MG23 protects the mouse from Ang II-induced hypertension, raising the possibility that the A210V variant might partially disable MG23 activity. Despite the Arg to Val substitution having a predicted benign effect, the C-terminal location of A210V may provide a mechanistic explanation for its effect on MG23 function as C-terminal domains are important regulators of structure and stability of other intracellular Ca^2+^ channels (Meissner 2017) (Parys and Vervliet 2020). Although we cannot say with confidence how A210V alters MG23 function beyond our AlphaFold3 predictions, given the protective effects of A210V are replicated in All of Us, this emphasizes the need for further investigations to understand the protective mechanism and to pinpoint new mechanisms for potential therapeutic value.

The second top-ranking variant, R229C, showed a risk effect on hypertension. In the All of Us study, R229C showed a trend of higher allele frequency in cases with hypertension compared to control, although the difference was not statistically significant. The low number of R229C carriers in All of Us affect formal statistical testing. R229C is also located in the C-terminus, and most importantly the substitution from Arg to Cys introduce a cysteine residue that human MG23 is devoid of (UniProt Q9BVC6). *TMEM109* was identified as the most enriched interaction partner of a palmitoyl acyltransferase (Haxhiraj et al. 2024), we therefore tested whether the introduction of a cysteine residue in the R229C variant created a new palmitoylation site within MG23. In-silico prediction and in-vivo assay confirmed the palmitoylation modification at Cys229. Mechanistically, palmitoylation can regulate Ca^2+^ ion channels and thereby Ca^2+^ signalling by modifying multimer structure (NCX1), altering affinity to lipid rafts (NCX1, Cav1.2) (Gök et al. 2020) (Kuo et al. 2023), and by regulating membrane expression (IP_3_R) (Fredericks et al. 2014). The palmitoylation at Cys229 in MG23 potentially provides alters to channel function and provides a mechanistic basis for its risk increasing effects.

Early structural studies proposed that MG23 exists in a multimeric structure. Chemical cross-linking analysis of purified recombinant rabbit MG23 suggested that the functional unit of MG23 exists in a homo-hexametric form, which can further assemble into a larger bowl-shaped structure capable of transient assembly and disassembly (Venturi et al. 2011). Since MG23 functions as an oligomeric channel, we next considered whether introducing a palmitoylated cysteine might alter subunit assembly or stability. AlphaFold3 models predicted closer association of the C-terminal regions in both R229C and palmitoylated-R229C complexes compared with WT and A210V MG23 (Supplementary Figure 6). Such changes in assembly may be functionally consequential: oligomeric plasticity in ion channels has recently been shown to modulate functional efficiency (Lansky and Scheuring 2026), and palmitoylation-dependent changes in ion channels are increasingly recognised as a mechanism in cardiovascular pathology (Main and Fuller 2022) (Zhang et al. 2025) (Gilchrist, Dickson-Murray, and Fuller 2026). These observations point to a possible mechanism whereby palmitoylation of Cys229 may promote MG23 oligomerisation, and the resulting dysregulation of MG23-mediated Ca²⁺ flux could disrupt ionic gradients across the ER/SR membrane, contributing to hypertension.

Our study has several limitations. First, due to less data available for other ethnicities in UKBB, we only included individuals of European ethnicity into our genetic analysis. This limited our ability to detect potential *TMEM109* associations in other ancestry groups and to generalize its hypertension association in a more diverse ethnicity background. Second, though we tested the sex differences in the association of A210V and diastolic blood pressure and identified stronger effect in females than males, our mechanistic data from the Ang II-mediated hypertensive mouse model and isolated VSMCs are from male mice only, which may not reflect the importance of sex differences in intracellular SR Ca²⁺ handling and in hypertension (Smith, Ni, and Grandi 2025).

Hypertension is the leading modifiable risk factor for cardiovascular disease, yet the molecular mechanisms underlying blood pressure regulation remain incompletely understood. Here we report a new role for MG23 in blood pressure regulation. We identified and replicated a protective variant providing a testable pathway for the development of new therapeutic strategies. We also identified a risk variant and showed that the introduction of a cysteine residue at site 229 enabled subsequent palmitoylation of MG23. Our AlphaFold3 simulations predicted that the R229C variant alter the oligomeric structure of MG23, potentially altering channel function to drive hypertension. Further characterization of MG23-medaited Ca^2+^ handling is needed to better understand these newly revealed mechanisms and the impact on vascular function.

## Data Availability

All data produced in the present study will be available online once certified by peer review and published

https://doi.org/10.17630/fe5f2be9-eace-4fc1-9ae5-2ef506e39237

## 6. Data availability

Pure repository link

## 7. Code availability

Codes for genetic analysis and visualization are available on: GitHub: https://github.com/guoxueyu/MG23

## 9. Acknowledgements

We thank Dr Amy Dorward for processing the pressure volume readings for the animal study and help with the data analysis. We thank Priyatam Dutta for helpful discussions. XG is supported by a Tenovus Tayside and NE Fife, Scotland, PhD Studentship awarded to SJP & SP (T22-30). AC is supported by a British Heart Foundation non-clinical PhD Studentship awarded to SJP (FS/PhD/26/29830). RCE is supported by a BBSRC funded studentship (BB/T00875X/1). Studies carried out in CE Murdoch laboratory were funded by Tenovus Tayside and NE Fife, Scotland (T18-23).

## 10. Author contributions

XG performed the UKBB genetic analysis and wrote the original draft under the supervision of SJP and SP. AC performed and analysed the cellular Ca^2+^ dynamic studies and RCE generated the plasmids, both under the supervision of SJP. CEM conducted the animal work. MP performed and analysed the palmitoylation studies under the supervision of WF. SJP and SP designed the project and wrote the manuscript with contributions from all authors.

## 11. Ethics declarations

## 12. Supplementary information

Supplemental Tables 1-9 and Supplemental Figures 1-7

