## Supplementary Figures 1-7 for "Altered function of MG23 plays a role in hypertension: evidence from experimental models and rare variants in the UK Biobank"

### Slide 1
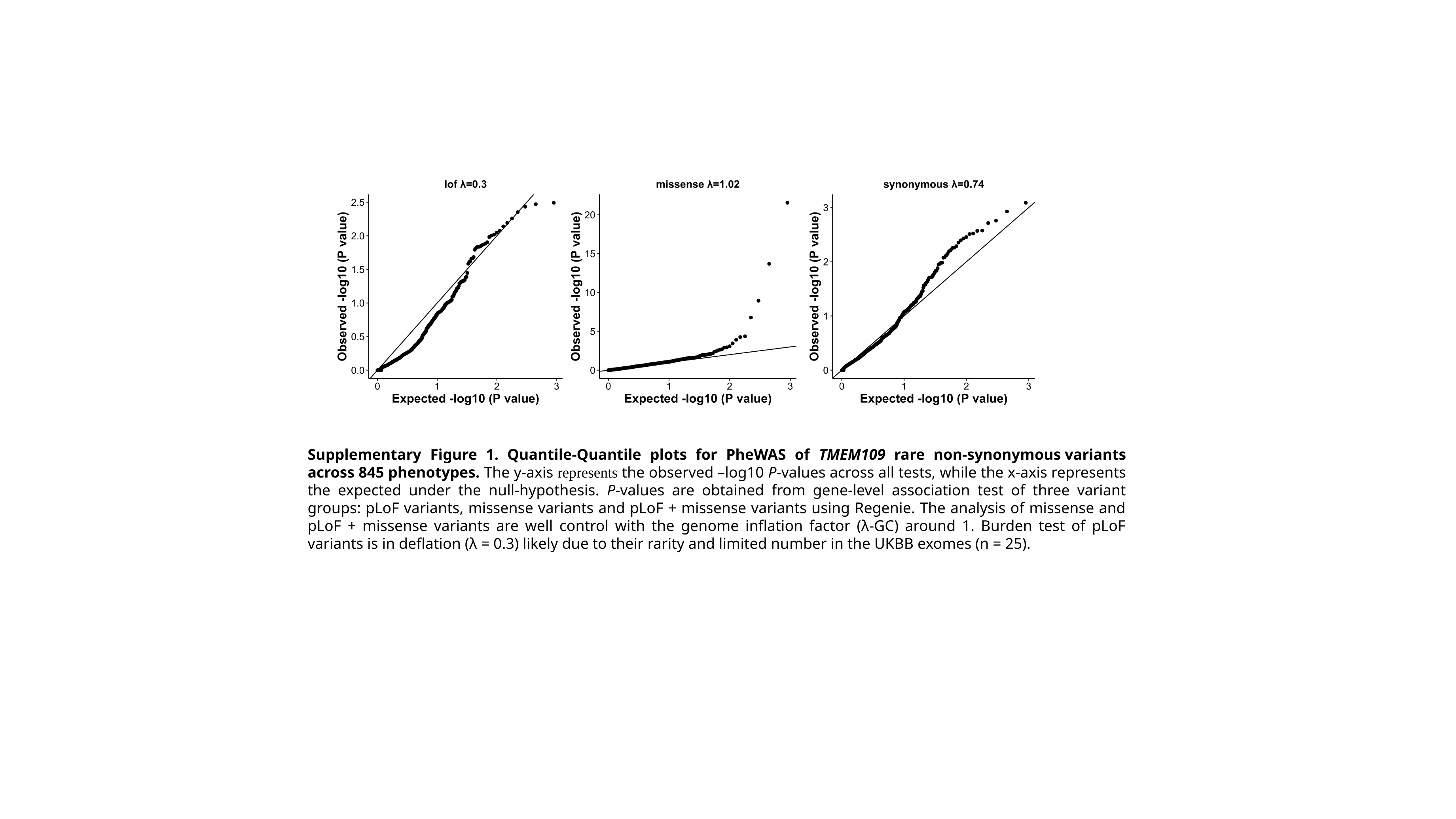

Supplementary Figure 1. Quantile-Quantile plots for PheWAS of TMEM109 rare non-synonymous variants across 845 phenotypes. The y-axis represents the observed –log10 P-values across all tests, while the x-axis represents the expected under the null-hypothesis. P-values are obtained from gene-level association test of three variant groups: pLoF variants, missense variants and pLoF + missense variants using Regenie. The analysis of missense and pLoF + missense variants are well control with the genome inflation factor (λ-GC) around 1. Burden test of pLoF variants is in deflation (λ = 0.3) likely due to their rarity and limited number in the UKBB exomes (n = 25).

### Slide 2
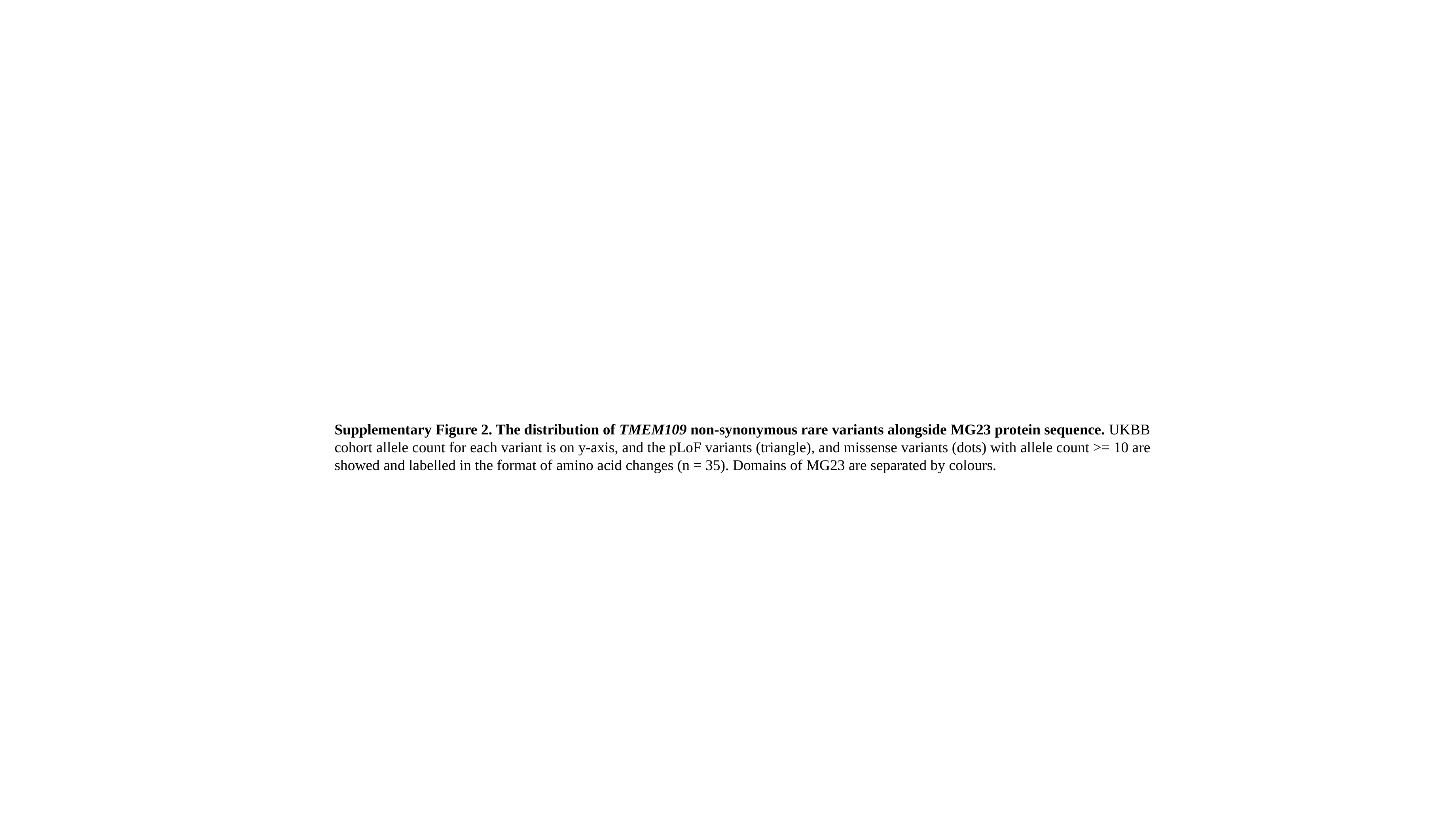

Supplementary Figure 2. The distribution of TMEM109 non-synonymous rare variants alongside MG23 protein sequence. UKBB cohort allele count for each variant is on y-axis, and the pLoF variants (triangle), and missense variants (dots) with allele count >= 10 are showed and labelled in the format of amino acid changes (n = 35). Domains of MG23 are separated by colours.

### Slide 3
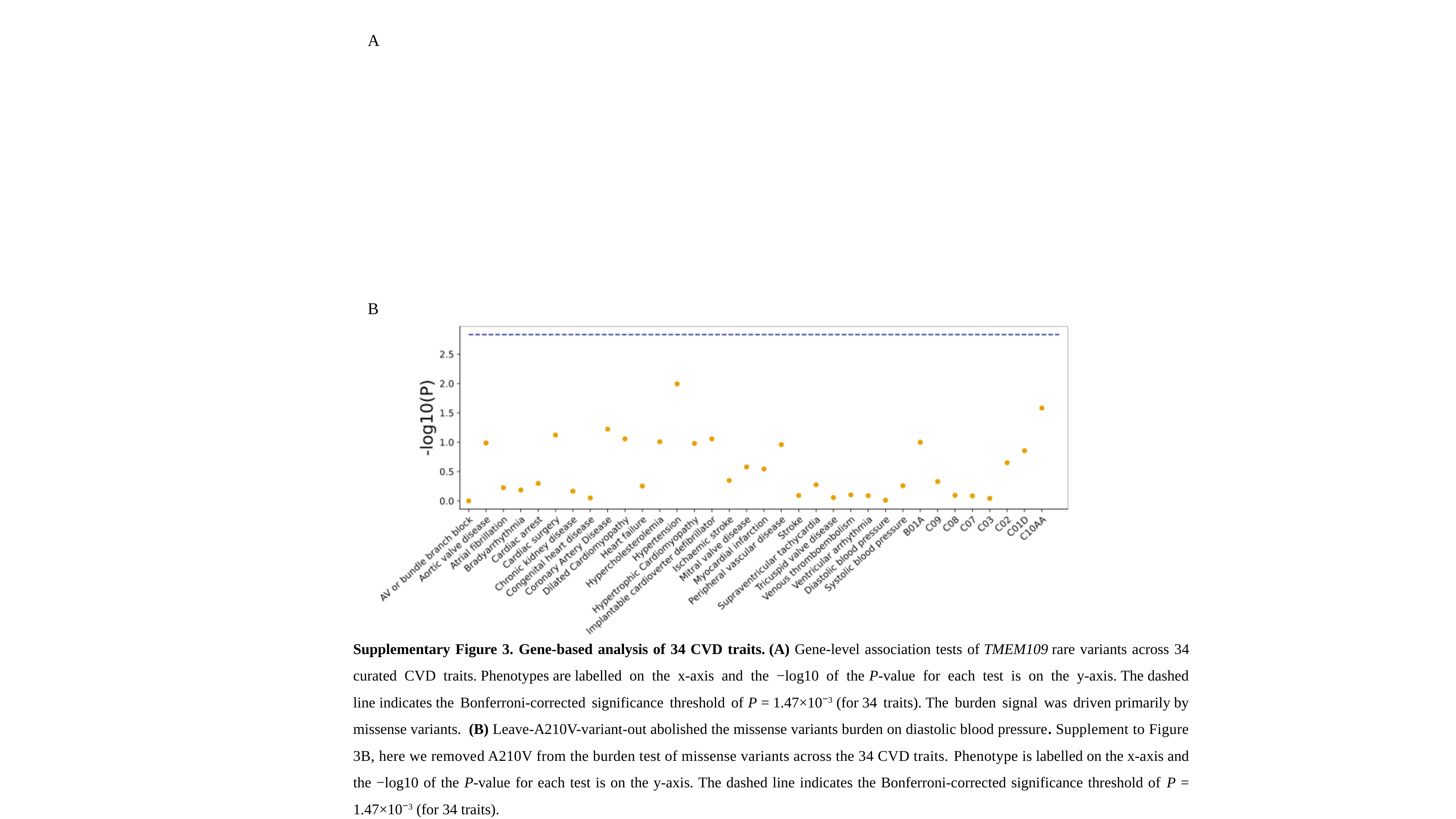

A
B
Supplementary Figure 3. Gene-based analysis of 34 CVD traits. (A) Gene-level association tests of TMEM109 rare variants across 34 curated CVD traits. Phenotypes are labelled on the x-axis and the −log10 of the P-value for each test is on the y-axis. The dashed line indicates the Bonferroni-corrected significance threshold of P = 1.47×10⁻^3^ (for 34 traits). The burden signal was driven primarily by missense variants.  (B) Leave-A210V-variant-out abolished the missense variants burden on diastolic blood pressure. Supplement to Figure 3B, here we removed A210V from the burden test of missense variants across the 34 CVD traits. Phenotype is labelled on the x-axis and the −log10 of the P-value for each test is on the y-axis. The dashed line indicates the Bonferroni-corrected significance threshold of P = 1.47×10⁻^3^ (for 34 traits).

### Slide 4
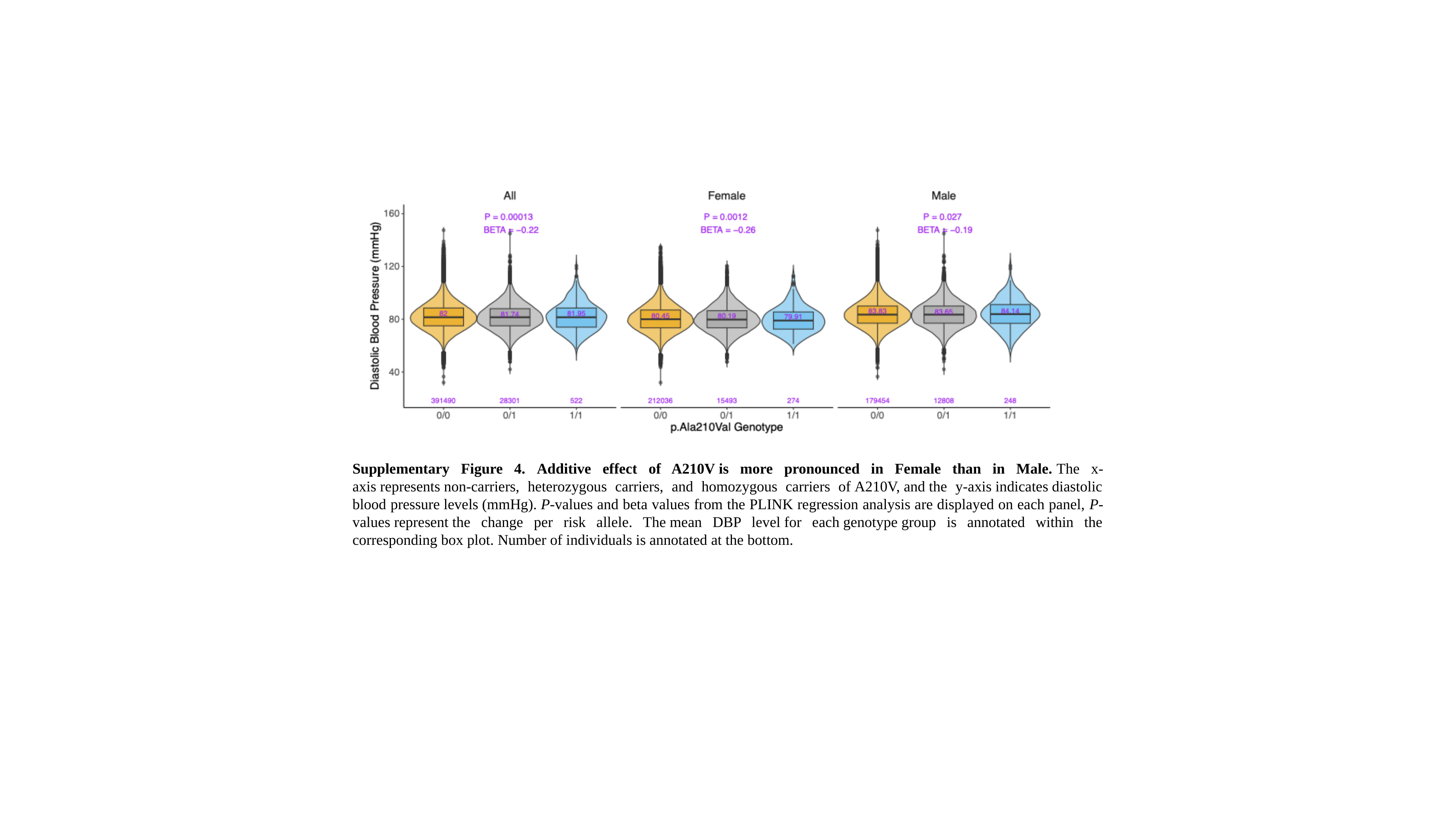

Supplementary Figure 4. Additive effect of A210V is more pronounced in Female than in Male. The x-axis represents non-carriers, heterozygous carriers, and homozygous carriers of A210V, and the y-axis indicates diastolic blood pressure levels (mmHg). P-values and beta values from the PLINK regression analysis are displayed on each panel, P-values represent the change per risk allele. The mean DBP level for each genotype group is annotated within the corresponding box plot. Number of individuals is annotated at the bottom.

### Slide 5
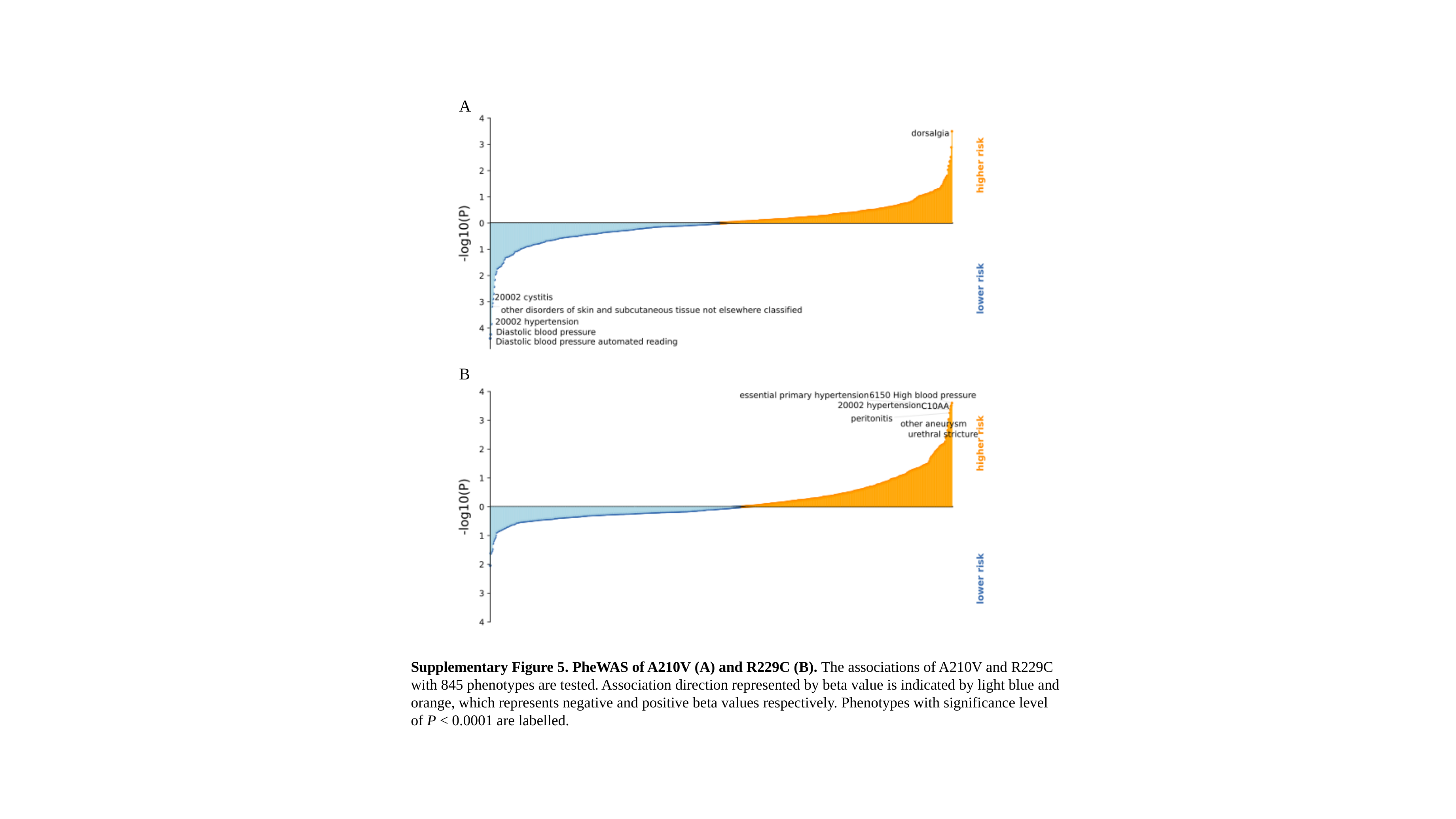

A
B
Supplementary Figure 5. PheWAS of A210V (A) and R229C (B). The associations of A210V and R229C with 845 phenotypes are tested. Association direction represented by beta value is indicated by light blue and orange, which represents negative and positive beta values respectively. Phenotypes with significance level of P < 0.0001 are labelled.

### Slide 6
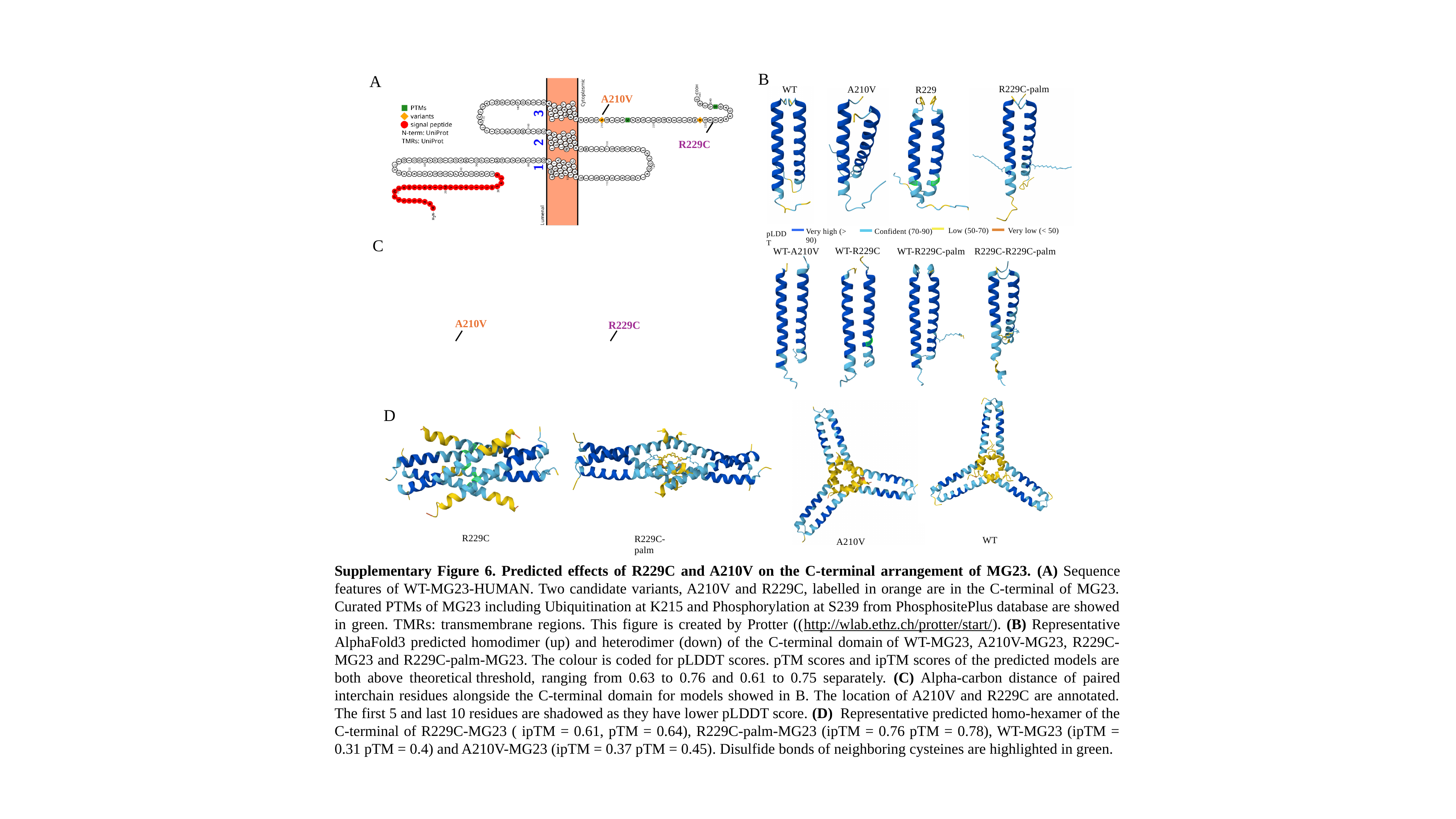

B
R229C-palm
WT
A210V
R229C
WT-R229C
WT-A210V
WT-R229C-palm
R229C-R229C-palm
Low (50-70)
Very low (< 50)
Confident (70-90)
pLDDT
A
A210V
R229C
Very high (> 90)
C
A210V
R229C
D
R229C
R229C-palm
WT
A210V
Supplementary Figure 6. Predicted effects of R229C and A210V on the C-terminal arrangement of MG23. (A) Sequence features of WT-MG23-HUMAN. Two candidate variants, A210V and R229C, labelled in orange are in the C-terminal of MG23. Curated PTMs of MG23 including Ubiquitination at K215 and Phosphorylation at S239 from PhosphositePlus database are showed in green. TMRs: transmembrane regions. This figure is created by Protter ((http://wlab.ethz.ch/protter/start/). (B) Representative AlphaFold3 predicted homodimer (up) and heterodimer (down) of the C-terminal domain of WT-MG23, A210V-MG23, R229C-MG23 and R229C-palm-MG23. The colour is coded for pLDDT scores. pTM scores and ipTM scores of the predicted models are both above theoretical threshold, ranging from 0.63 to 0.76 and 0.61 to 0.75 separately. (C) Alpha-carbon distance of paired interchain residues alongside the C-terminal domain for models showed in B. The location of A210V and R229C are annotated. The first 5 and last 10 residues are shadowed as they have lower pLDDT score. (D)  Representative predicted homo-hexamer of the C-terminal of R229C-MG23 ( ipTM = 0.61, pTM = 0.64), R229C-palm-MG23 (ipTM = 0.76 pTM = 0.78), WT-MG23 (ipTM = 0.31 pTM = 0.4) and A210V-MG23 (ipTM = 0.37 pTM = 0.45). Disulfide bonds of neighboring cysteines are highlighted in green.

### Slide 7
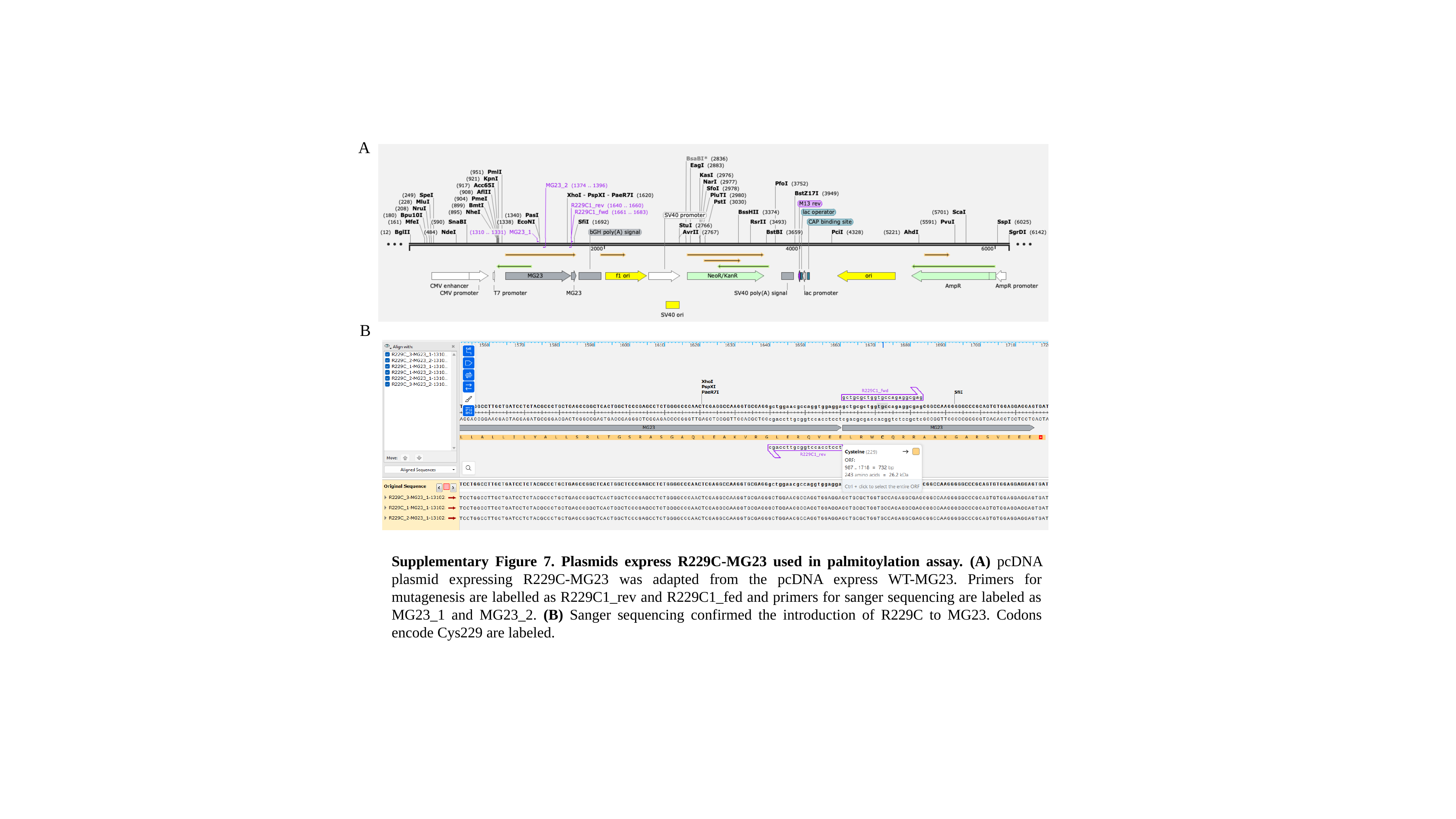

A
B
Supplementary Figure 7. Plasmids express R229C-MG23 used in palmitoylation assay. (A) pcDNA plasmid expressing R229C-MG23 was adapted from the pcDNA express WT-MG23. Primers for mutagenesis are labelled as R229C1_rev and R229C1_fed and primers for sanger sequencing are labeled as MG23_1 and MG23_2. (B) Sanger sequencing confirmed the introduction of R229C to MG23. Codons encode Cys229 are labeled.
